# Improving patient-centered communication and antibiotic use with information sheets for acute respiratory tract infections: study protocol for a pragmatic cluster randomized trial in Danish general practice (INFO-ARTI)

**DOI:** 10.64898/2026.12.14.26370398

**Authors:** Lotti Eggers-Kaas, Dorte Ejg Jarbøl, Anna Mygind, Alina Zalounina Falborg, Janus Laust Thomsen, Malene Plejdrup Hansen

**Affiliations:** Center for General Practice at Aalborg University, Aalborg, Denmark; Research Unit of General Practice, University of Southern Denmark, Denmark; Research Unit for General Practice at Aarhus University, Aarhus Denmark; Department of Public Health, Aarhus University, Aarhus, Denmark

**Keywords:** Acute respiratory tract infections, Antibiotics, General practice, Patient-centered communication, Information sheets

## Abstract

**Background:** Facing a post-antibiotic era in which antibiotics will no longer be effective against bacterial infections, identifying strategies to reduce antibiotic use becomes critical, given that any use contributes to the development of antimicrobial resistance. In Denmark, general practice is responsible for about 75% of antibiotic prescriptions, with acute respiratory tract infections (ARTIs) consisting one of the most common indications. Patient-centered communication has shown potential to reduce antibiotic prescribing for ARTIs. To support patient-centered communication, when managing ARTIs, three information sheets have been developed. The information sheets can be used when patients present in general practice with symptoms of acute pharyngotonsillitis, acute rhinosinusitis or acute bronchitis.

The primary aim of this project is to assess the impact of introducing three information sheets on the proportion of antibiotics prescribed during the initial consultation for patients presenting with symptoms of ARTI in Danish general practice. Secondary, we aim to evaluate the effects on patient-centered communication.

**Methods:** This protocol outlines a pragmatic, two-arm, parallel-group, cluster-randomized trial. Patients will be recruited from Danish general practice, which will be randomized in a 1:1 allocation to either the intervention group, receiving the information sheets, or the control group receiving usual care. Eligible participants are individuals aged ≥18 years who present with symptoms of ARTI in general practice.

**Discussion:** The project has the potential to facilitate patient-centered communication regarding the benefits and risks of antibiotic treatment for ARTIs, thereby increasing awareness of the consequences associated with excessive antibiotic use. This may ultimately support healthcare professionals, in collaboration with their patients, in making more informed decisions regarding antibiotics in the future.

**Trial registration ClinicalTrials.gov:** NCT07383350. Registered 01.26.2026. Medical Research Ethics Committee, Denmark: 16-0500-9/16-0500-34.

**Structured summary:** 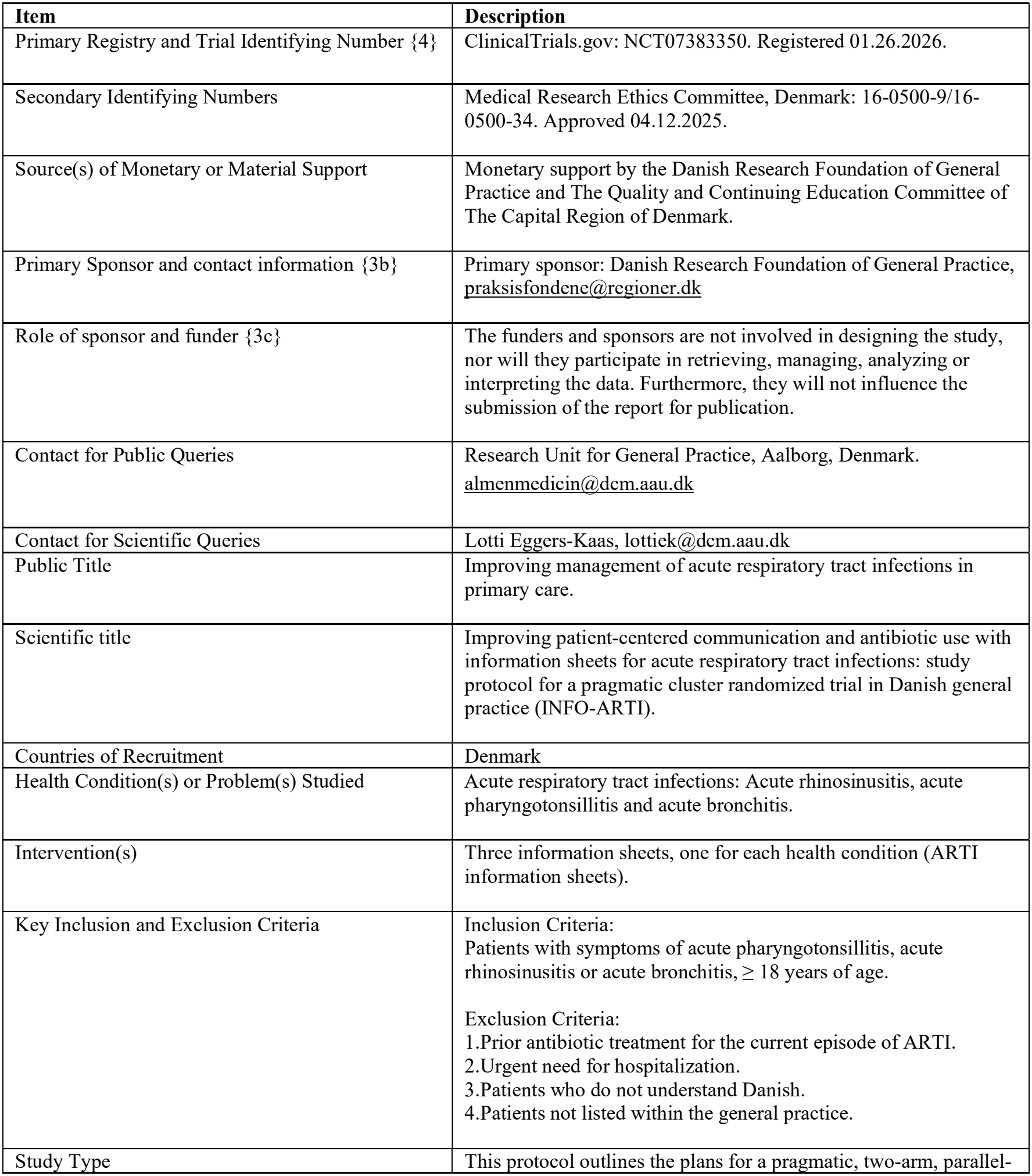

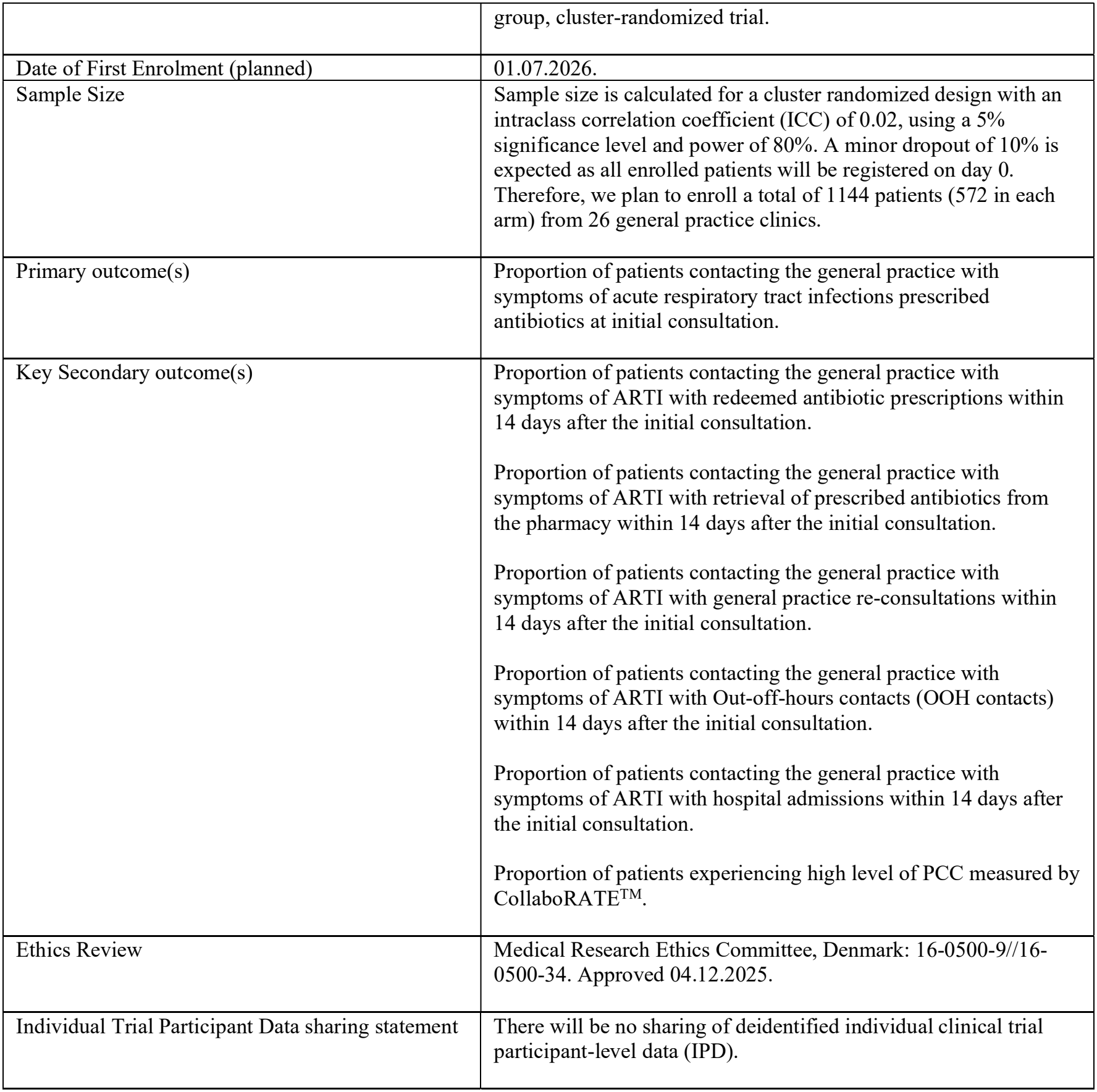

## Introduction

### Background and rationale

The post-antibiotic era refers to a time when antibiotics may no longer be effective against common bacterial infections, leading to significant setbacks in modern medicine, with routine surgery procedures and chemotherapy becoming unsafe^1^. Furthermore, antimicrobial resistance is projected to cause up to 10 million deaths annually by 2050^2^. Consequently, identifying strategies to reduce antibiotic use is paramount, as any use of antibiotics contributes to the development and spread of antimicrobial resistance^3^.

General practice is responsible for about 75% of the human use of antibiotics in Denmark^4^, with acute respiratory tract infections (ARTIs) being among the most common indications^5^. ARTIs constitute a complex group of infections, such as for example acute rhinosinusitis, acute pharyngotonsillitis, acute bronchitis and pneumonia^6^.

Most ARTIs are self-limiting infections. Nevertheless, substantial evidence demonstrates that antibiotics are frequently prescribed for these condidtions^7–9^. Understanding the underlying dynamics of patient and healthcare professionals’ interactions that lead to antibiotic prescribing is essential for developing effective strategies to reduce unnecessary prescriptions.

The general practitioners’ (GPs’) perceptions that patients expect antibiotics can increase the likelihood of prescribing them^10^. Patients’ preferences regarding antibiotic treatment are often not explored in order to avoid potential conflict and to preserve the GP-patient relationship^11^. Importantly, a previous Danish study found that only a minority of patients with ARTI symptoms anticipated antibiotic treatment^12^. Hence, facilitating communication between patients and healthcare professionals concerning the preferences and expectations of the patient may reduce antibiotic prescribing.

Shared decision making (SDM) has demonstrated potential to reduce antibiotic prescribing for ARTIs^13^, as SDM aims to promote patient-centered communication by incorporating patients’ knowledge, values, and preferences into decisions regarding symptom magagement^14^. A Canadian study reported a reduction in patient-reported antibiotic consumption for ARTIs following a comprehensive SDM intervention consisting of two 2-hour training sessions for GPs, supplemented by a decision aid^15^. Also, a recent Australian study documented a more balanced conversation about benefits and harms of antibiotic use for ARTIs, when introducing SDM accompanied by a short GP self-training video and a decision aid^16^.

Inspired by SDM, members of our research group have developed three Danish two-page information sheets on antibiotic use for ARTIs (ARTI information sheets). The ARTI information sheets are developed to facilitate patient-centered communication in the encounter between patients and healthcare professionals in general practice, potentially leading to more rational antibiotic prescribing.

Translating research evidence into routine clinical practice remains a persistent challenge. To facilitate the effective implementation of the ARTI information sheets in Danish general practice, it is essential to obtain robust and context-sensitive insights into their feasibility, acceptability, and practical application in everyday clinical workflows.

### Explanation for the choice of comparator

Participants assigned to the control group will receive usual care for ARTI-related consultations in Danish general practice. Usual care for patients presenting with symptoms of an ARTI follows the recommendations outlined by The Danish College of General Practitioners (DSAM)^19^.

## Objectives

The primary aim of this trial is to assess the impact of introducing three ARTI information sheets on the proportion of antibiotics prescribed during the initial consultation for patients presenting with symptoms of ARTI in Danish general practice.

Secondary, the trial aims to evaluate the effect of introducing the ARTI information sheets on patient-centered communication (PCC) as reported by the patient. Additionally, the trial will investigate the proportion of redeemed antibiotic prescriptions, antibiotic retrieval, return consultation to general practice, Out-of-hours contacts (OOH contacts), and hospitalization occurring within the 14-day follow-up period.

Finally, the trial will provide knowledge on which of the three information sheets are utilized, whether their use influences consultation time, and to what extent the ARTI information sheets are perceived as meaningful in daily clinical practice.

We hypothesize that introducing the three information sheets with coherent training into general practices will facilitate patient-centered communication (PCC) during consultations between patients and healthcare professionals, thereby promoting a more rational use of antibiotics for patients with ARTI in general practice.

## Methods: Patient and public involvement, and trial design

### Patient and public involvement

The ARTI information sheets were presented to a user panel at the Research Unit for General Practice in Aalborg during spring 2025. This user panel consists of patient representatives from various patient organisations in Denmark.

The content of the ARTI information sheets was evaluated, and it was discussed how and when the sheets should be introduced to the patients when seeking general practice with symptoms of ARTI. In addition, all enrolled trial participants are asked to report upon patient-centred communication during the trial.

### Trial design

This is a study protocol for a pragmatic two-armed, parallel-group, cluster-randomized trial designed to investigate whether the introduction of ARTI information sheets in general practice enhances PCC and reduces the proportion of antibiotic prescriptions at initial consultation during the management of patients presenting symptoms of ARTI.

Prior to developing this protocol, we conducted a feasibility study on the introduction of the ARTI information sheets in general practices to identify potential barriers and facilitators to their implementation (unpublished results).

Randomization is conducted at the level of general practice, which is allocated to either the intervention or control group in a 1:1 allocation ratio. The allocation ensures a balanced distribution of smaller and larger general practices across both arms (Figure 1). The protocol is in line with the SPIRIT 2025 statement: defining standard protocol items for clinical trials^17^.

**Figure 1:**
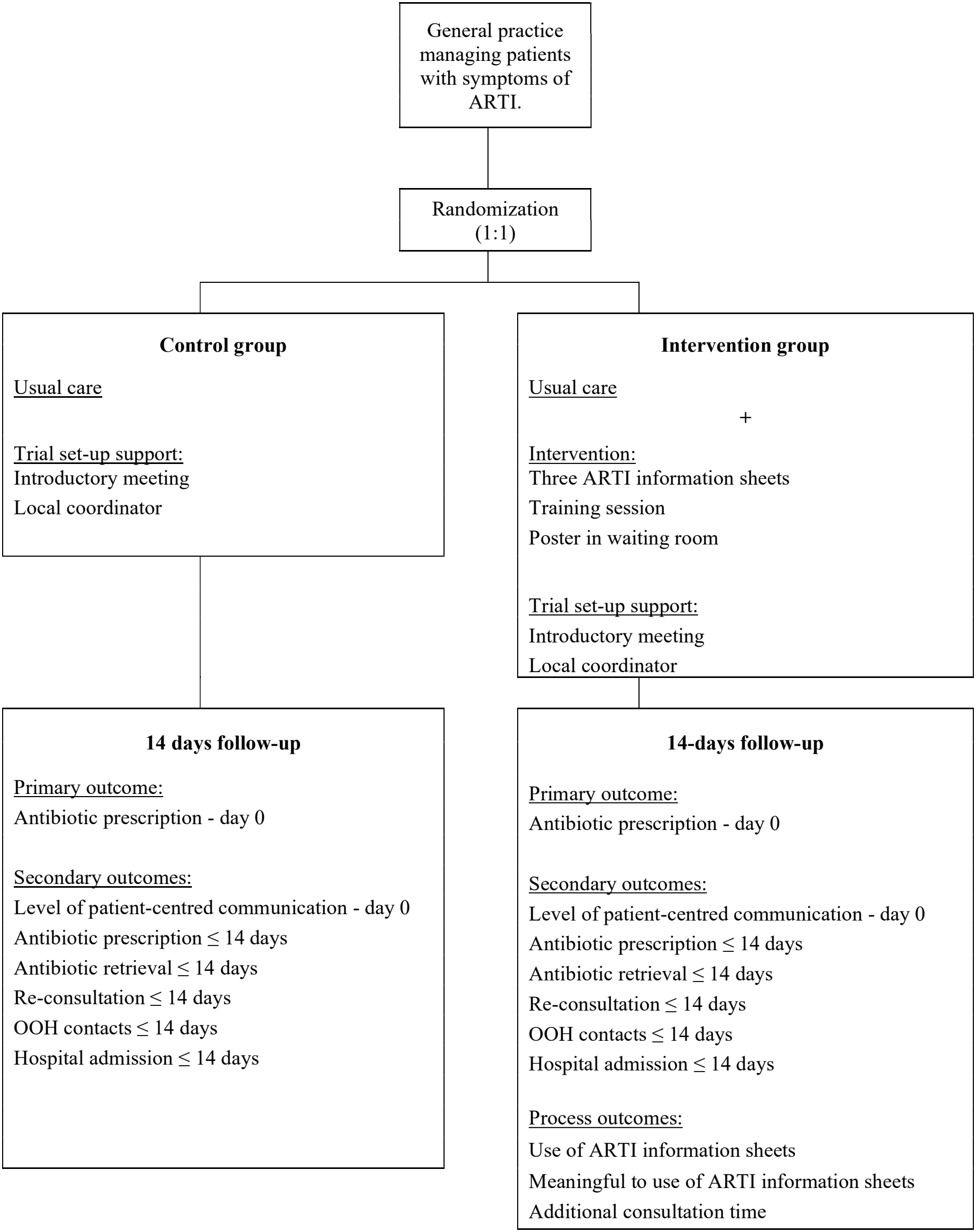
Study design chart

## Methods: Participants, interventions and outcomes

### Trial setting

The trial is anchored at the Center for General Practice at Aalborg University, Denmark. From January 2026 to April 2026, patients will be recruited from Danish general practice. We plan to recruit general practice from four out of five regions in Denmark: The North Denmark Region, the Region of Southern Denmark, and the Capital Region of Denmark.

### Characteristics of the people who are needed for the trial

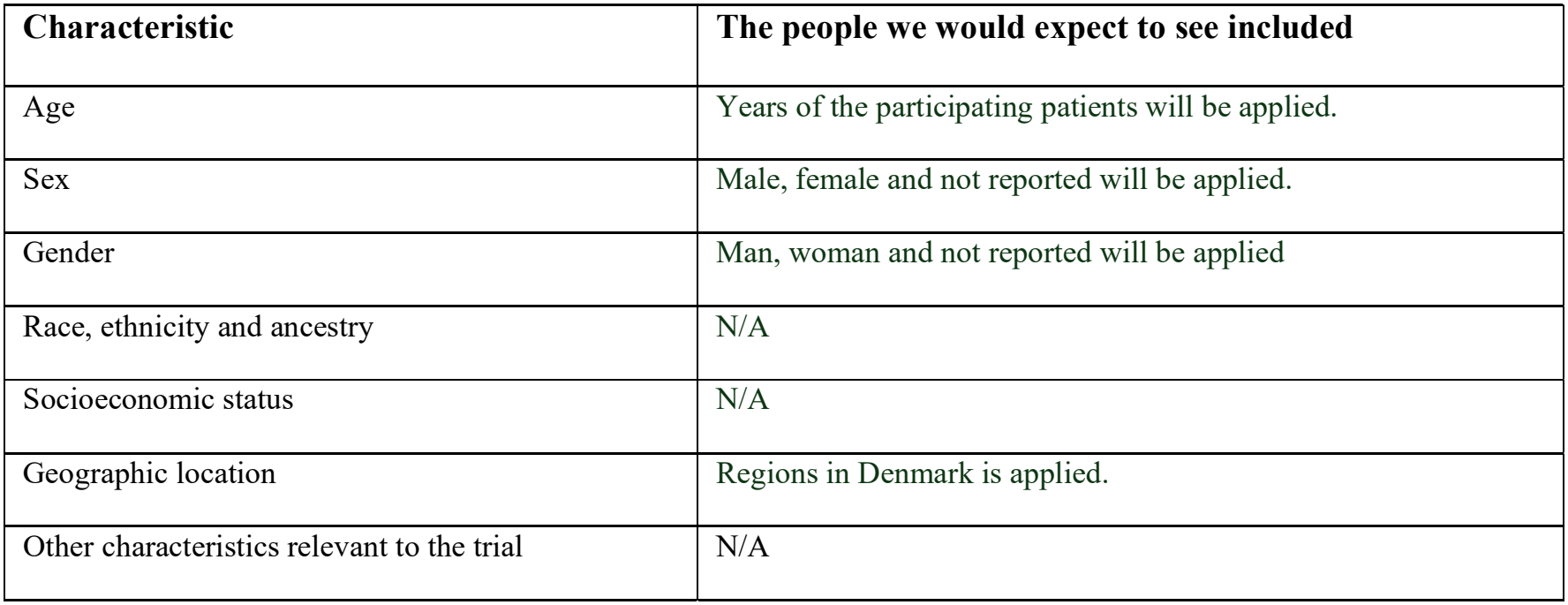

### Eligibility criteria for participants

#### Inclusion criteria

Eligible patients must contact the general practice with symptoms of either acute pharyngotonsillitis, acute rhinosinusitis or acute bronchitis and should be aged ≥ 18 years.

#### Exclusion criteria

1) Prior antibiotic treatment for the current episode of ARTI.
2) Urgent need of hospitalization.
3) Patients who do not understand Danish.
4) Patients not listed within the general practice.

All eligible participants must be provided with written information with an opportunity to decline participation (opt-out consent) before being enrolled in the study.

General practices who have participated in the feasibility study or have participated in the development of the ARTI information sheets are not invited to participate in this trial.

### Eligibility criteria for sites and those delivering interventions

Healthcare professionals conducting consultations with patients presenting to general practice with symptoms of an ARTI.

### Who will take informed consent?

The intervention is delivered during a general practice consultation, which has a duration of approximately 10-15 minutes per patient. To ensure that general practice can enroll participants within the short time span of a consultation, it is of great importance to minimize time spent on project administration. To support adherence and minimize the time required for participant enrolment, we plan not to apply a regular consent, but to implement an “opt-out” consent procedure. This approach aligns with Danish guidelines for low risk clinical trials^18^ as the intervention does not exceed the standard treatment provided to patients presenting with symptoms of ARTIs.

Healthcare professionals in general practice will identify applicable patients contacting general practice with ARTI symptoms. The healthcare professional (HCP) delivering the consultation (e.g. GP or practice staff) will provide written information about the trial to patients meeting the inclusion criteria and none of the exclusion criteria at initial consultation. This applies for control as well as intervention general practice.

Patients will be informed about their right to opt-out of participating by simply filling in the last page of the written information with name, date and signature and handing it to the HCP. Furthermore, the patients can request additional time to think prior to participation and are informed about their right to withdraw from the project at any time without providing any reason. If the patient wishes to withdraw consent, the patient is informed to contact general practice and fill in the last page of the written information. The completed forms of opt-out are collected and safely stored in the general practice to ensure that there is not collected any additional information on patients opting-out.

### Additional consent provisions for collection and use of participant data and biological specimens

The participants are informed about data storage and data utilization within this study. Data will be anonymized after complete data collection by removing personal identities ensuring that no data can be linked directly back to the individual. The data will be deleted five years after the last publication.

## Intervention and comparator

### Intervention and comparator description

Participants assigned to the control group will be handled according to usual care for ARTI patients presenting in Danish general practice. Usual care of patients with symptoms of an ARTI aligns with the recommendations described by The Danish College of General Practitioners (DSAM)^19^.

### Intervention description

The intervention consists of three ARTI information sheets, a training session for participating HCPs facilitated via a poster for the staff room, and a poster for the waiting room. According to the recommendations from DSAM, it is advised to involve the patient in the considerations regarding possible benefits and potential adverse effects of antibiotics for ARTIs^19^. This intervention is therefore designed to serve as a tool to aid the involvement of the patient as part of standard management of patients with symptoms of ARTIs. The intervention has been refined according to findings from a feasibility study (data unpublished). Please see below for detailed information on each intervention component.

### The information sheets

Patients attending an intervention general practice can, in addition to usual care, be presented with one of three ARTI information sheets (depending on symptoms). The three information sheets have been developed in collaboration between patients, nurses, GPs and university researchers – and aim to serve as a dialogue-tool between the patient and HCP. The ARTI information sheets address symptoms of either acute rhinosinusitis, acute pharyngotonsillitis or acute bronchitis. The ARTI information sheets provide information about benefits and harms of antibiotic treatment, selfcare options, time of recovery, and when to reconsult. The three ARTI information sheets are each available as a two-page handout leaflet, an A3 poster and a pdf file.

### Training session

The training session, provided for all HCPs within an intervention general practice, consists of a one-hour session (Table 1). This training session will provide insight into patient-centered communication and a discussion of the content of the three ARTI information sheets and how to use these during the consultation. During the training session the participating HCPs will be exposed to a poster for the staff room, designed to provide information on patient-centered communication and a stepwise approach to apply the ARTI information sheets during the consultation.

**Table 1:** Training session outline.

| **Timeline** | **Content** |
|---|---|
| 10 minutes | Talk about the use of the ARTI information sheets active together with the patient, when deciding whether to use antibiotics or not.<br>1. Talk about treatment decision: “*We will now talk about which treatment to use for your condition*”.<br>2. Talk about treatment options: **Use the information sheets**. *“We will now talk about benefits and harms of antibiotics for your condition and how to manage symptoms at home”.*<br>3. Make a treatment decision: *“We will now decide which treatment is best for your symptoms”*. |
| 15 minutes | Review of the ARTI information sheets - Each sheet contains information on (use info on ARTI information sheets and poster):<br>1. What is my condition?<br>2. Pros and cons on antibiotics for the specific condition<br>3. Self-care options<br>4. Estimate of recovery time<br>5. Safety – guidelines<br>In addition:<br>A presentation of the newest flow-charts from DSAM clinical guidelines on ARTIs<sup>19</sup>. |
| 15 minutes | Agreement on a local implementation plan on how to use ARTI information sheets in their general practice.<br>- Who will introduce the information sheets to the patient in our general practice?<br>- How and when during consultation will you use the ARTI information sheets? |
| 10 minutes | Introduction to the online registration in REDcap® and the written information for the patients. |
| 10 minutes | Plan for follow-up with local project coordinator. |

### Poster for the waiting room

The three A3 posters will be displayed in the general practice’ waiting room. The posters will each provide illustrations of one of the three ARTI information sheets (acute pharyngotonsillitis, acute rhinosinusitis or acute bronchitis). Alternatively, the pdf files can be displayed on digital screens in the waiting room, if preferred by the participating general practices. The intention of these waiting room posters (A3 or pdf file) is to familiarize the patients with the ARTI information sheets prior to the consultation with the HCP.

### Sustainability of the intervention

An intervention package will be delivered to each intervention clinic. It contains an appropriate number of the three A4 ARTI information sheets, a staffroom poster, and a waiting room poster (A3 poster and pdf-file). This package enables the intervention to easily become a standard offer for management of patients with symptoms of ARTIs in all Danish general practices, if deemed appropriate after ended trial period.

### Trial set-up support

An introductory meeting will be arranged in each clinic, intervention as well as control group. At this meeting the project lead LEK will inform about the study in detail including data handling. Furthermore, a local project coordinator will be appointed within each general practice, who will be in close contact with the project lead LEK during the trial period.

All participating general practices are financially compensated for participating in the introductory meeting and for enrolling a minimum of 40 patients per clinic with a total amount of 13,461.88 DKK per general practice.

### Criteria for discontinuing or modifying allocated intervention/comparator

The HCPs are to discontinue the intervention (application of the ARTI information sheets) if an unexpected situation arises, e.g. patients suddenly present symptom exacerbation during the initial consultation. Furthermore, patients may request to discontinue the intervention at any time.

### Strategies to improve adherence to intervention/comparator

During the trial, a local coordinator will be appointed within each general practice. The local coordinator will be contacted by e-mail or phone by the project lead LEK twice a month to assure adherence to the intervention.

### Concomitant care permitted or prohibited during the trial

General practices randomized to the control group are restricted to accessing the three ARTI information sheets and any of the supporting materials in the entire trial period. No additional concomitant care is restricted at any time.

### Ancillary and post-trial care

All consultations considered in this trial are carried out by HCPs. Therefore, patients participating in the trial are insured by the Danish Patient Compensation Association. The participating general practices are insured via the Occupational Injuries Insurance Act^20^.

### Outcomes

**The primary outcome** measure is the proportion of patients contacting the general practice with ARTI symptoms prescribed antibiotics at the initial consultation (day 0). We hypothesize that the proportion of antibiotics prescribed at the initial consultation will be lower in the intervention group compared to the control group.

Additional outcomes are divided into secondary outcomes and process outcomes (for the intervention group only), as presented in Table 2.

**Tabel 2:**
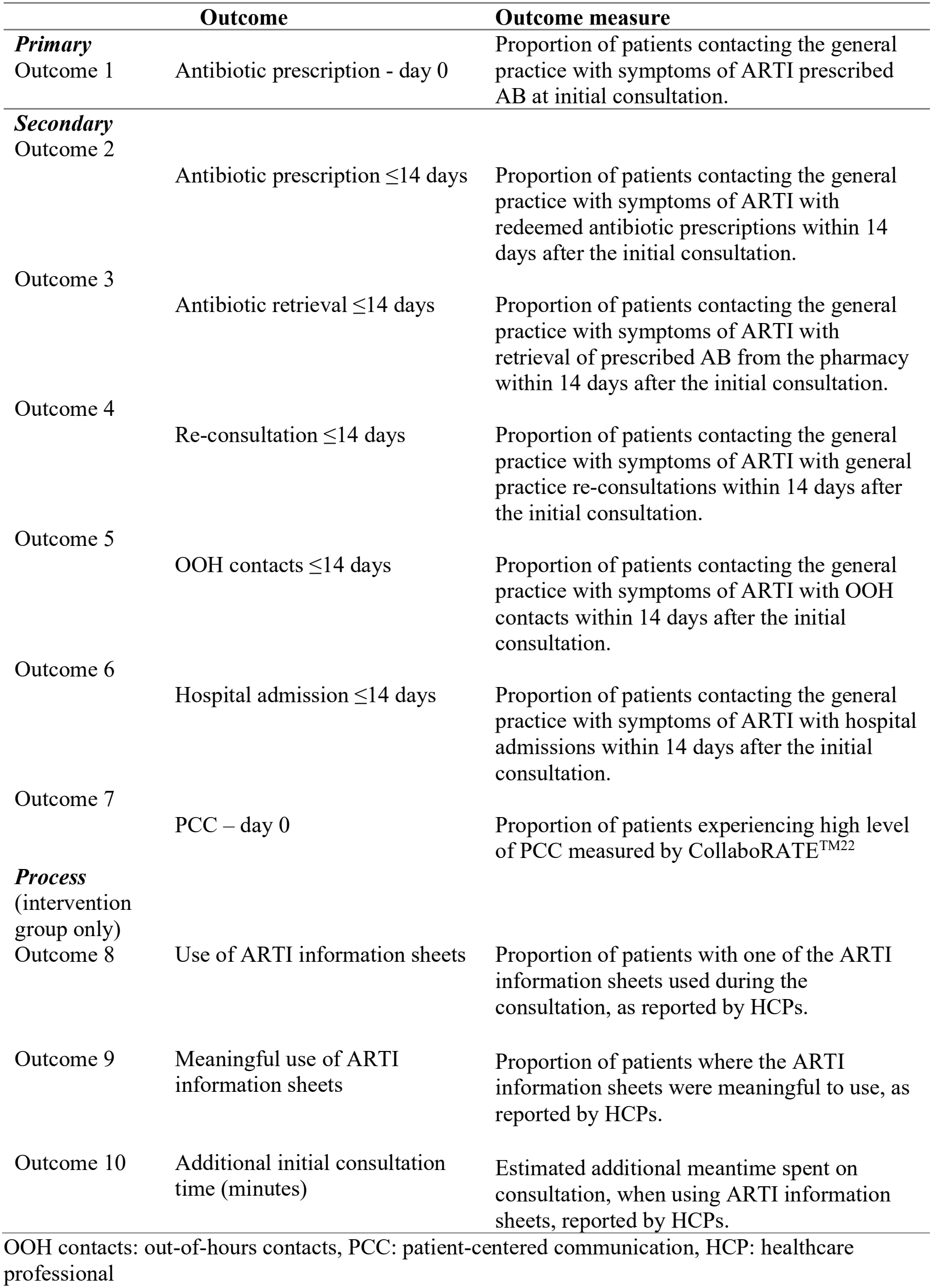
Primary, secondary and process outcomes.

### Harms

Even though we do not expect any adverse events, there might be events we do not know of and cannot anticipate. Therefore, the general practices are asked to report any unexpected events. All unexpected events will be presented to a safety committee. The last author will chair the safety committee composed of an experienced GP and a senior researcher with substantial experience within implementation research.

### Participant timeline

Eligible patients presenting symptoms of ARTI will be identified by the HCP in the participating general practices. The HCP will provide written information regarding the trial and give the patient time to think whether they wish to participate or not. Within the intervention group, HCPs will access the patient and decide whether to use one of the three ARTI information sheets to use during initial consultation in addition to usual care. Both the intervention and the control group will complete an electronic case report form (e-CRF) in the Research Electronic Data Capture (REDCAP®) system^21^. The following information will be provided by the HCPs for each participating patient: antibiotic prescription (yes/no), diagnosis (ICPC-2), estimate consultation time, and telephone number for the patient. In addition, intervention general practices will report on the use of ARTI information sheets (yes/no), if yes, which of the three ARTI information sheets used and whether it was meaningful to use during consultation. Figure 2 presents the SPIRIT 2025 diagram on the schedule of enrolment, interventions, and assessments^17^.

**Figure 2:**
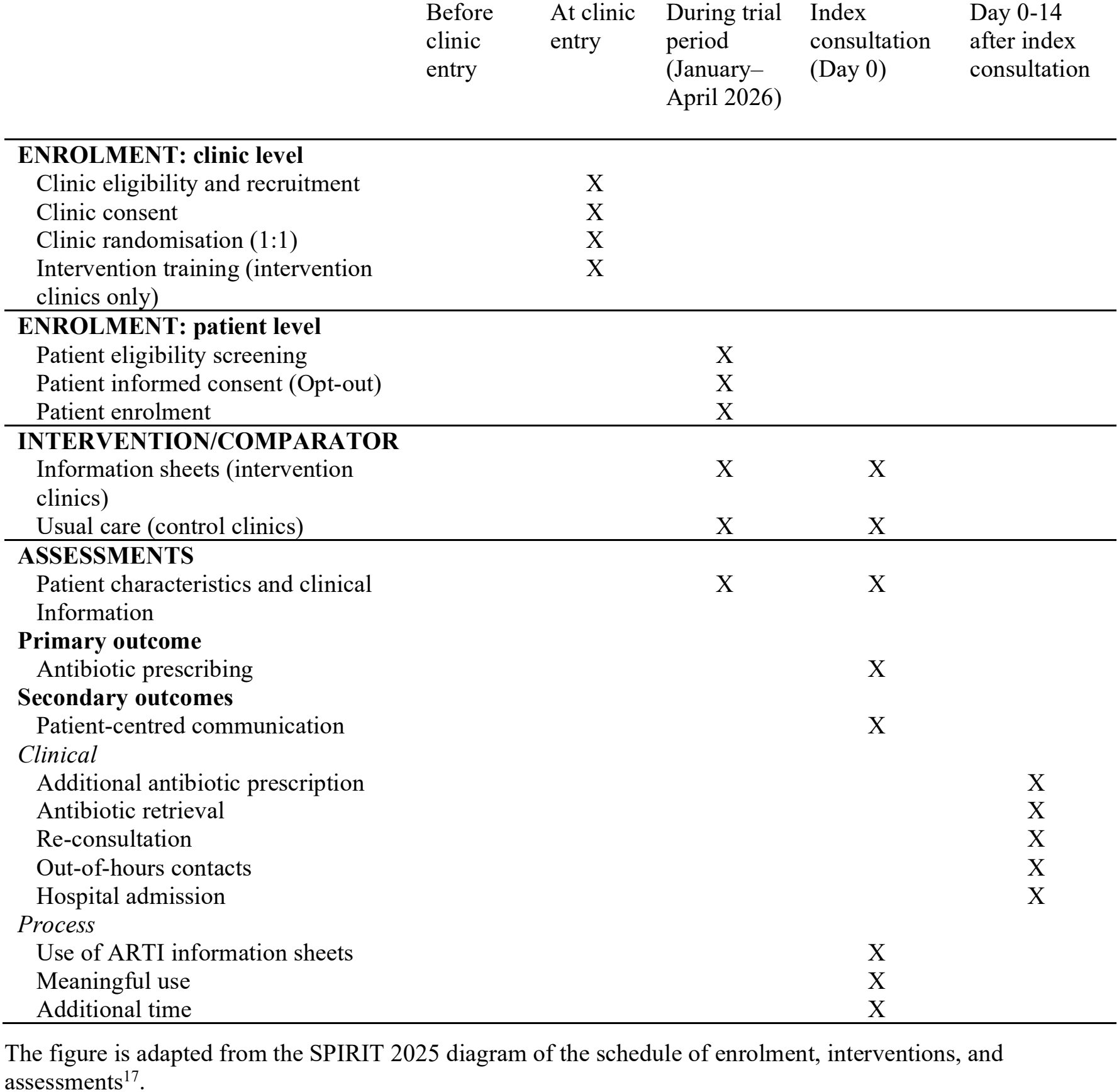
SPIRIT 2025 diagram

### Sample size

Overall, about 30% of Danish patients presenting with symptoms of ARTI are treated with antibiotics^6^. By making the ARTI information sheets available to HCPs in general practice we assume to detect a 10% reduction in antibiotic use for ARTIs - from 30% to 20%. Sample size is calculated for a cluster randomized design with an intraclass correlation coefficient (ICC) of 0.02, using a 5% significance level and power of 80%. A minor dropout of 10% is expected as all enrolled patients will be registered on day 0. Therefore, we plan to enroll a total of 1144 patients (572 in each arm).

### Recruitment

Preliminary recruitment of participating general practices has been initiated in august 2025. However, recruitment of general practices is an extremely difficult task, and therefore will take place on a continuous basis throughout the project period. An updated list with information about all participating general practices participating will be provided for the Medical Research Ethics Committees at trial closure.

The recruitment strategi is as follows:

1. A publicly available list of all Danish general practices is accessed.
2. General practices are randomly contacted by phone and by email with an invitation to participate.
3. General practices that wish to participate will be re-contacted to arrange a date for the introduction meeting.
4. General practices are randomized according to the stratification factors described in {16a.

A total of 1144 eligible patients will be enrolled during the trial period. Each general practice is expected to enroll a minimum of 40 patients during the trial period. In our preliminary feasibility study, we learned that an average sized general practice (2 GPs/clinic) will include about two ARTI patients a week during winter season. Therefore, we plan a study period of about five months.

## Assignment of interventions: randomisation

### Sequence generation: who will generate the sequence

Allocation and sequence generation will be manual generated by the project lead LEK during the continuous enrolment of general practices. General practices will be paired up into two clinics, one intervention clinic and one control clinic, as soon as the clinics agree upon participation.

### Sequence generation: type of randomisation

To ensure balance across intervention and control groups, stratified randomization is applied. Stratification factor will be clinic size (small: 1-2 GPs and large: ≥ 3 GPs). Hence, creating two stratums, stratum A (small) and stratum B (large).

### Allocation concealment mechanism

The allocation of general practices will not be concealed for the research team during the randomization process due to the continuous enrolment of general practices and the subsequent pairing of general practices. Furthermore, the delivery of the ARTI information sheets cannot be concealed at trial commencement.

### Implementation

The sequence of allocations will be generated by one of the researchers according to the two stratums.

## Assignment of interventions: blinding

### Who will be blinded

Owing to the type of intervention, neither HCPs within the general practices nor participating patients are blinded to allocation of intervention or control, as the intervention design does not accommodate blinding of participants. General practice and patient identifiers will be anonymized prior to the start of the outcome assessment and data analyses, and the research team will be blinded to their identity.

### How will be blinding be achieved

An external data analyst will anonymize the dataset prior to outcome assessment and data analyses.

### Procedure for unblinding if needed

Not needed for this trial.

## Data collection and management

### Plans for assessment and collection of outcomes

The data provided by HCPs and patients will be collected via online surveys directly sending data to Research Electronic Data Capture (REDCap©). Additional data from electronic health records (EHR) and shared medication records (SMR) will be manually registered within each general practice and entered into REDCap©. REDcap© provides a secure web-based platform to create and manage an online database and survey.

### Baseline characteristics for participating general practices and HCPs

Baseline characteristics of the participating general practices and HCPs are obtained at the introductory meeting and registered in REDCap© by the project lead LEK.

- Information about the general practices: type of clinic (solo, collaboration or partnership practice), number of patients listed, number of HCPs offering ARTI consultations and scheduled duration of ARTI consultation.
- Information about the individual HCPs offering ARTI consultations within each clinic (professional background, age and sex).

### Data collection for enrolled patients reported by HCP, day 0

The HCP will complete an Electronic Case Report Form (e-CRF) for each ARTI patient immediately after the initial consultation to collect data on the primary outcome: if antibiotic was prescribed (yes/no). Furthermore, the HCPs will report on:

- Patient baseline characteristics: date of initial consultation, diagnosis (ICPC-2 code), symptom(s), phone number and social security number which include information on age, sex.
- Duration of the consultation (minutes).

In addition, if allocated to the intervention group, the HCPs will after each consultation report on:

- Use of ARTI information sheets (yes/no).

∘ If yes, indicate which of the three ARTI information sheets are used.
- Meaningful to use ARTI information sheets, perspective of HCP (yes/no).

### Patient reported data

It is of great importance to explore the level of patient involvement, to ensure that the intervention supports the national recommendations on standard management of patients with symptoms of ARTIs^19^.

To retrieve information on the level of patient-centered communication, each participating patient is asked to fill in a short survey. The survey does not contain any sensitive information regarding the health of the patient. A link is sent automatically to the participant’s mobile phone one hour post initial consultation. Data from the survey will be captured directly into REDCap©. The validated questionnaire, CollaboRATE^™22^, is used to address the process of shared decision making and the resulting patient-centered communication.

The patients will be asked to assess three questions on a 10-point likert scale (0: No effort was made to 9: Every effort was made):

1) *How much effort was made to help you understand your health issues?*
1) *How much effort was made to listen to the things that matter most to you about your health issues?*
3) *How much effort was made to include what matters most to you in choosing what to do next?*

To provide data protection for the participating patients, a Short Message Service (SMS) will be delivered via SureSMS^23^. If the participant cannot or do not wish to receive the survey via SMS, a paper version of the CollaboRATE™ can be provided at the initial consultation. The paper version will be stored in a brief within each general practice. The project lead LEK will collect these filled in paper questionnaires and enter data into REDCap©.

## Data from medical records

At each participating general practice, information from the electronic health records (EHR) and the shared medication records (SMR)of all enrolled patients will be retrieved. The patients will be informed about this when entering the project.

## Data from shared medication records

The appointed local coordinator within each general practice will oversee data extraction from the SMR system after the end of the project period. Any additional antibiotics issued and the retrieval of antibiotics by the patient from day 0 until day 14 will be registered and transferred to REDCap©. This trial includes all antibiotic prescriptions and whether they are retrieved by the patient, issued exclusively for enrolled patients during the follow-up period.

## Data from electronic health records

Data on re-consultations, OOH contacts and hospital admissions will be retrieved from EHR within each general practice and transferred via portable hard drive and saved at a secure server at Aalborg University. The data from EHR must be provided from initial consultation until day 14. An independent observer will survey the data extraction (e.g., a secretary in general practice or a student worker).

### Plans to promote participant retention and complete follow-up

We expect minimal loss to follow-up data for the primary outcome, as all enrolled patients will be registered at initial consultation (day 0). Data retrieved from the electronic medical record and the electronic medical chart will be obtained from all enrolled patients, unless the patient declines to participate prior to data retrieval. However, we anticipate that some patients will not succeed in responding to the patient questionnaire. Patients failing to complete the questionnaire distributed one hour after initial consultation (day 0) will receive a reminder SMS with a link to the questionnaire the following day (day 1).

### Data management

#### Data collection

Data is collected by e-CRFs and surveys through REDCap© registered by HCPs and patients. Both e-CRFs and surveys will incorporate range checks to ensure valid data entry and reduce data entry errors in REDCap©. Information on the primary outcome (antibiotic prescription at the index consultation) will be mandatory.

#### Data transfer

All data will be transferred to Stata Version 18, statistical software. To track all data handling, an audit trail will be created in REDCap©. In Stata 18 a DO-file will be created to ensure data validity and management of missing data. Hereafter, the data analysis will be performed.

#### Data security

Storing and handling of all data will be aligned with the General Data Protection Regulation (GDPR) and The Danish Personal Protection Act. All personal data obtained in this study will be stored on a secure server provided by Aalborg University and can only be accessed by assigned project members connected to data management. A data management agreement between Center for General Practice at Aalborg University and SureSMS will be entered.

### Confidentiality

To protect personal information of the enrolled patients, data will be stored on a secure server at Aalborg University. Storing will be upheld for a period of five years after finalizing the study, consistently with the European Code of Conduct for Research Integrity.

## Statistical methods

### Statistical methods for primary and secondary outcomes

#### Descriptive analyses

The continuous baseline characteristics and outcomes will be summarized as means with standard deviations or medians with interquartile intervals, as appropriate, depending on whether the data follows a normal distribution. Categorical baseline characteristics and outcomes will be presented as frequencies and proportions. All variables, except process-outcomes, will be presented separately for each randomization group. The process outcomes will be presented only for the intervention group.

#### Inferential analyses

Multilevel mixed-effect logistic regression will be performed on primary outcome to estimate odds ratio with 95% confidence interval for antibiotic prescribing when exposed to the ARTI information sheets compared to the control group. The model will allow for random effects associated with the intercept for each cluster (i.e. general practice). A similar regression model will be applied to compare the secondary outcomes (“Antibiotic prescription ≤14 day”, “Antibiotic retrieval ≤14 days”, “Re-consultation ≤14 days”, “OOH contacts ≤14 days”, “Hospital admission ≤14 day” and “PCC – day 0”) between the intervention and control groups. To account for multiple testing, the Holm–Bonferroni method will be used for the secondary outcomes, and both the unadjusted and adjusted p-values, as well as confidence intervals, will be presented. A two-tailed p-value < 0.05 will indicate statistical significance. All analyses will be performed with Stata statistical software, version 18.

### Who will be included in each analysis

As this is a pragmatic trial, all analyses will be conducted on an intention-to-treat (ITT) basis. Clinics and patients will be analysed in the groups to which the CP clinics were originally allocated, regardless of adherence to the intervention.

### How missing data will be handled in the analysis

The analysis of the primary outcome will be performed on all participants, disregarding follow-up. We do not expect any missing values as the eCRF demands all fields to be answered prior submission.

Missing values may be observed regarding the secondary outcome on PCC reported by the patient. The patient questionnaire also demands alle fields replied prior to submission, however, some patients may not submit the questionnaire at all. If so, the analysis of patient reported outcomes (PRO) and subgroup analysis involving PRO data will be conducted using complete-case data only.

### Methods for additional analyses (e.g. subgroup analyses)

Subgroup interaction analyses will be conducted to assess whether the level of patient-centered communication (as reported by the patient) and the type of healthcare professional group (HCP group) managing the patient modify the relationship between the intervention-status and the primary outcome.

To explore the use of the ARTI information sheets during the consultation, subgroup analysis of the primary outcome will be performed according to whether the ARTI information sheets were used during the consultation (i.e., a per-protocol analysis).

### Interim analyses

No interim analysis is planned.

### Protocol and statistical analysis plan

Statistical analysis plan will be integrated into the study protocol.

## Oversight and monitoring

### Composition of the coordinating centre and trial steering committee

The INFO-ARTI trial originates from the Center for General Practice at Aalborg University, Denmark. The project lead, MD, Lotti Eggers-Kaas (LEK), is responsible for the delivery of the ARTI information sheets and the coherent training session. Furthermore, the project lead LEK will provide support for the general practices during the trial and oversee the data collection. The project lead LEK will receive guidance and support from the senior research team members and an assigned senior statistician to ensure trial progress.

### Composition of the data monitoring committee, its role and reporting structure

We do not expect any serious adverse events when using the ARTI information sheets waiving the need for a data monitoring committee.

### Frequency and plans for auditing trial conduct

Data and documentation of the study will be made available when needed for independent regulatory authorities.

### Protocol amendments

The Danish Medical Research Ethics Committees will be informed if any of the following protocol amendments are made; change of the protocol that affects the conduct of the study, including study design, procedures, and expected study completion.

Furthermore, an update of the trial registration on Clinicaltrials.gov will be made if any of the beforementioned amendments are made.

### Dissemination policy

The results of this trial will be published in international, peer-reviewed journals. The study will be reported in accordance with CONSORT guidelines^24^.

Also, study results will be communicated to the public via, for example, social media and to peers at national and international meetings. The results will expectedly be presented at Danish national meetings for GPs and at the General Practice Research on Infections Network yearly meeting.

## Discussion

This trial will explore the potential of reducing antibiotic prescribing for patients presenting to Danish general practice with ARTI symptoms.

Most ARTIs are self-limiting conditions and require no antibiotic treatment, nevertheless antibiotics are often prescribed. Facilitating a dialogue exploring the knowledge and preferences of ARTI management between the HCP and the patient can potentially contribute to a more rational use of antibiotics

One of the strengths of the INFO-ARTI trial is that participating general practices are cluster randomized to either intervention or control group making sure that any spillover effect between each consultation and HCP within the general practice are considered.

Moreover, we include the patients’ perception of their level of involvement in the management of their symptoms as well as the HCPs’ perceived meaningfulness when using the ARTI information sheets.

However, the trial is limited in the lack of blinding the participants between intervention and control group. Blinding has been assessed as impossible to carry out since the HCP has to bring forward the ARTI information sheets when applying the intervention.

## Trial status

The study has been approved by the Medical Research Ethics Committee, Denmark December 2025. We plan to enroll the first participant in the beginning of January 2026, and the recruitment of patients is expected to be finalized at the end of April 2026.

## Abbreviations

ARTIs: acute respiratory tract infections
GPs: General practitioners
SDM: Shared decision making
ARTI information sheets: Information sheets on antibiotic use for ARTIs
PCC: Patient-centered communication
OOH contacts: Out-of-hours contacts
HCP: Healthcare professional
ICC: Intraclass correlation coefficient
EHR: Electronic health record
SMR: Shared medication report
e-CRF: Electronic case report form
HCP-group: Healthcare professional group
DSAM: The Danish College of General Practitioners

## Declarations

## Supporting information

ckecklist spirit 2025

## Data Availability

As this paper is a Study protocol, no data is available.

## Acknowledgements

We acknowledge the important and extensive preliminary work done by the team of patients, nurses, GPs and researchers on developing the ARTI information sheets. Furthermore, we express our gratitude to the HCPs and patients participating in the feasibility study prior to the development of this trial protocol.

## Authors’ contributions

LEK is the project lead and has led the development of the protocol as part of her PhD project at the Research Unit of General Practice in Aalborg. AM, DJ, JLT and MPH are supervisors of the PhD candidate LEK—and have all contributed to protocol development and revision. AZF is a statistician and has experience of working with cluster design. All authors approved the final protocol manuscript.

## Sources of funding and other support

The INFO-ARTI trial is financially supported by The Foundation for General Practice and by The Committee for Quality and Continuing Education in General Practice, Capital Region of Denmark with 121.156,88 DKK allocated for remuneration of the general practices. Currently we are awaiting additional funding, however, if unsuccessful, the Research Unit for General Practice in Aalborg will provide the remaining resources. Open access funding is provided by Center for General Practice, Aalborg University. The funders will not participate in the study design, conduction of the study, analyzing results, or writing the report.

## Availability of data and materials

When data entry is completed, the e-CRFs and surveys will be locked. The dataset is transferred to a secure server at Aalborg University. The project lead LEK and coauthors will have access to the final dataset before publication. The dataset will be stored for a period of five years after completing the study.

## Ethics approval and consent to participate

This trial has been approved by the Medical Research Ethics Committee in Denmark. Registration number: 16-0500-9/16-0500-34. It was approved by 04.12.2025. Specifically, this trial has been approved to apply “opt-out-consent” for all enrolled patients.

## Consent for publication

Not applicable.

## Competing interests

The authors declare no competing interests.

## Notes

### Competing Interest Statement

The authors have declared no competing interest.

### Clinical Trial

NCT07383350

### Author Declarations

Medical Research Ethics Committee, Denmark: 16-0500-9/16-0500-34. Approved 04.12.2025.

